# Plasma cell-free RNA atlas reveals brain–periphery dysregulation in schizophrenia

**DOI:** 10.64898/2026.12.10.26370110

**Authors:** Yiyang Wang, Chune Li, Wen Lu, Xue Li, Shutian Lin, Yanmei Ju, Yudan Zhang, Huiyao Zhao, Zhao Yang, Bao Zhang, Cailing Wei, Yijun Li, Wei Wang, Shen Li, Xueqin Song, Xiancang Ma, Ruijin Guo, Feng Zhu

**Affiliations:** Shaanxi Provincial Key Laboratory of Biological Psychiatry, The First Affiliated Hospital of Xi’an Jiaotong University, Xi’an, Shaanxi, China; Center for Translational Medicine, The First Affiliated Hospital of Xi’an Jiaotong University, Xi’an, Shaanxi, China; Center for Brain Science, The First Affiliated Hospital of Xi’an Jiaotong University, Xi’an, Shaanxi, China; Department of Psychiatry, The First Affiliated Hospital of Xi’an Jiaotong University, Xi’an, Shaanxi, China; Department of Psychiatry, The First Affiliated Hospital of Zhengzhou University, Zhengzhou, Henan, China; Human Microbiome Institute, Shaan Probiomicros Co.,Ltd., Taizhou, Zhejiang, China; College of Medicine and Forensic, Health Science Center of Xi’an Jiaotong University, Xi’an, Shaanxi, China; Brain Assessment & Intervention Laboratory, Tianjin Anding Hospital, Mental Health Center of Tianjin Medical University, Tianjin, China

**Keywords:** Schizophrenia, Plasma cell-free RNA, Illness stages, Tissue-of-origin deconvolution, Molecular classification

## Abstract

Monitoring central pathology and brain–periphery interplay in schizophrenia (SCZ) is hindered by brain inaccessibility and leukocyte dominance in whole blood. Here, we construct a multicenter plasma cell-free RNA (cfRNA) atlas across 536 participants (467 discovery; 69 Tianjin validation) profiling 29,813 protein-coding and noncoding transcripts. The atlas delineates 781 globally and 1,078 stage-resolved dysregulated transcripts (103 first-episode to 437 chronic), coupling myeloid chemotaxis with platelet–cytoskeletal and MHC-II suppression and showing cross-cohort pathway concordance. Circulating cfRNA captures depleted synaptogenic modulators (*THBS1*, *SPARC*, *CLU*) and elevated postsynaptic transcripts (*SHANK1/3*, *GRIN3A*) synchronized with a four-tier splicing–translation–retromer–ATPase continuum. Multi-resolution deconvolution resolves halved subcortical (8.55% vs. 17.13%) versus elevated cortical and cerebellar/spinal contributions tracking functioning and negative symptoms, alongside hepatic, muscular, arterial, and pituitary shifts defining cortical–arterial and pituitary–subcortical axes. Translating these signatures, a 239-gene model (first-episode AUC 0.92; external 0.902) and a compact 47-gene panel (external 0.838) distinguish SCZ from controls while mapping psychosis and functioning, advancing noninvasive liquid biopsy detection.

## Introduction

Schizophrenia (SCZ) is a devastating neuropsychiatric syndrome marked by profound heterogeneity in psychotic symptoms, cognitive decline, psychosocial disability, and long-term clinical trajectories^1^. While large-scale genomic studies have converged on synaptic organization and neuronal excitability as primary etiological substrates^2^, and postmortem brain transcriptomics have delineated widespread cortical and subcortical molecular pathology^3^, translating these insights into living patients remains a formidable challenge. Crucially, SCZ is increasingly recognized not merely as an isolated brain disorder, but as a systemic condition involving dysregulated immunoinflammatory cascades, metabolic and hepatic perturbations, vascular endothelial dysfunction, and neuroendocrine imbalance. Although whole-blood and leukocyte transcriptomic studies have identified peripheral immune and transcriptional correlates of SCZ^4^, cellular blood profiles are dominated by circulating hematopoietic lineages. Consequently, conventional blood assays cannot resolve transcriptional signals originating from the living brain or non-hematopoietic peripheral parenchyma, leaving the molecular architecture of brain-body cross-talk in SCZ uncharted.

Plasma cell-free RNA (cfRNA) liquid biopsy offers a transformative, non-invasive solution to this anatomical barrier by capturing acellular transcripts actively secreted via extracellular vesicles or passively released from diverse organs into the bloodstream. Unlike cellular blood RNA, plasma cfRNA dynamically mirrors tissue-specific transcriptional activity across the human body, enabling real-time monitoring of marrow reconstitution^5^, maternal-fetal physiology during pregnancy^6^, and organ-specific pathology in oncology and systemic diseases^7^. Total RNA sequencing has been benchmarked across human biofluids and extracellular vesicle preparations, with RNA recovery and transcript detection varying by sample type^8^. Crucially, circulating cfRNA carries resolvable central nervous system (CNS)-derived signals across the blood-brain barrier: in Alzheimer’s disease, plasma cfRNA profiles recapitulate postmortem cortical transcriptional alterations during symptomatic illness^9^ and identify presymptomatic pathology years before clinical onset^10^. These advances position plasma cfRNA as an ideal molecular readout for decoding both central neurobiology and systemic organ homeostasis in living patients with neuropsychiatric disorders.

Recent advances in computational deconvolution using whole-body single-cell and tissue reference atlases-such as Tabula Sapiens^11^ and the Genotype-Tissue Expression (GTEx)^12^ compendium-have further empowered the dissection of tissue- and cell-type-specific contributions to the plasma cell-free transcriptome^13–15^. In SCZ, however, three fundamental questions remain unresolved: (i) whether plasma cfRNA reliably captures canonical genetic and postmortem synaptic pathology alongside intracellular homeostatic cascades across independent cohorts; (ii) whether multi-resolution deconvolution can disentangle regionally distinct CNS contributions (e.g., cortical, subcortical, and cerebellar/spinal compartments) that would otherwise be masked by whole-brain pooling, and define their compositional coupling with vascular, endocrine, and metabolic peripheral tissues; and (iii) whether circulating cfRNA signatures can be distilled into a parsimonious, generalizable biomarker panel for objective clinical classification across illness stages.

Here, we generated a comprehensive plasma cfRNA atlas of SCZ across 536 participants from three clinical centers, encompassing a discovery cohort (n = 467) stratified across first-episode, mid-course, and long-term illness stages and an independent validation cohort from Tianjin (n = 69). By integrating differential expression, coexpression network analysis, and cross-cohort replication, we first demonstrate that circulating cfRNA faithfully captures cortical pyramidal-neuron synaptic perturbations embedded within four tightly covarying intracellular homeostasis programs: RNA splicing, translation initiation, retromer/endolysosomal sorting, and mitochondrial bioenergetics. Next, by comparing two GTEx v8 reference resolutions within a compositional data framework, we uncover opposing subcortical versus cortical and cerebellar/spinal cfRNA dynamics that track with clinical functioning, alongside two reproducible brain-periphery axes-a stage-invariant cortical-to-arterial neurovascular balance and a chronicity-linked pituitary-to-subcortical neuroendocrine balance. Finally, we develop and externally validate a 239-gene elastic-net classifier and a translation-ready 47-gene panel in the independent validation cohort, establishing a systems-level foundation for interrogating brain-body pathophysiology and advancing non-invasive molecular diagnostics in SCZ.

## Results

### Global and stage-resolved plasma cfRNA landscape of SCZ

To characterize the circulating cell-free transcriptome of schizophrenia (SCZ), we profiled plasma cfRNA across 467 participants in a two-center discovery cohort (Xi’an and Zhengzhou; 280 patients spanning 62 first-episode [FES], 72 mid-course [MCS], and 146 long-term [LTS] cases, alongside 187 healthy controls [HCs]; Fig. 1a and Table 1) and 69 participants in an independent Tianjin cohort (39 patients with SCZ and 30 HCs; Fig. 1a and Table S1). Following quality control and filtering (mean raw count >2 across discovery samples; Table S2), we detected 29,813 annotated transcripts in the discovery cohort, comprising 17,138 protein-coding genes (57.5%), 9,198 long noncoding RNAs (lncRNAs; 30.9%), 2,841 pseudogenes (9.5%), and 636 transcripts of other biotypes (2.1%). Independent profiling of the Tianjin cohort recovered 32,811 transcripts with a comparable biotype distribution (53.0% protein-coding, 32.0% lncRNAs, and 12.5% pseudogenes; Fig. 1b).

**Fig. 1.**
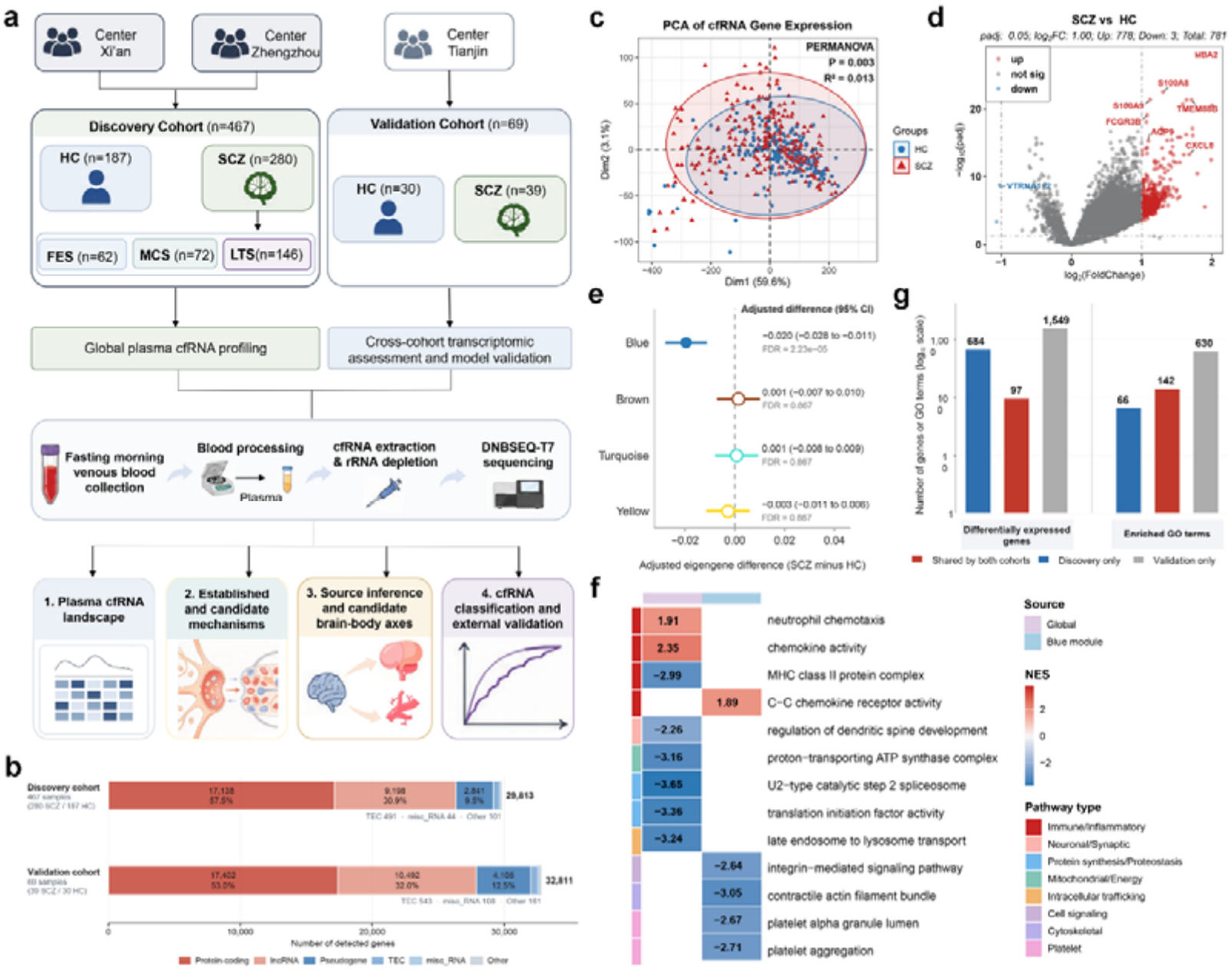
Discovery and validation of a plasma cell-free RNA signature for schizophrenia. **a** Study designs. Discovery cohort: Xi’an (179 SCZ, 98 HC) and Zhengzhou (101 SCZ, 89 HC), comprising 280 SCZ (62 first-episode, 72 mid-course, 146 long-term) and 187 HC. Validation cohort: Tianjin (39 SCZ, 30 HC). **b** Genes detected in each cohort(detected in at least one sample with mean count > 2 across all samples), split by GENCODE biotype. **c** PCA of VST-normalised expression. PERMANOVA on Euclidean distances, 999 permutations (P = 0.003, R² = 0.013). Ellipses are 95% concentration ellipses. **d** SCZ versus HC: 781 differentially expressed genes. **e** WGCNA module eigengene difference (SCZ-HC), adjusted, with 95% CI. Filled symbol, FDR < 0.05; open, not significant. **f** Gene Set Enrichment Analysis (GSEA) results for the global SCZ vs HCs differential-expression signature (Global) and the Blue WGCNA module (Blue), presented as normalized enrichment scores (NES). Pathways are grouped by biological function. **g** Differentially expressed genes (left group) and enriched GO terms (right group) shared by both cohorts or unique to one. Blue, discovery only; red, shared; grey, validation only.

**Table 1.** Demographic and clinical characteristics of the discovery cohort.

| Characteristic | SCZ (n = 280) | Healthy controls (n = 187) | P value |
|---|---|---|---|
| Age, mean (SD), y | 37.2 (11.6) | 37.0 (11.7) | 0.863 |
| Male sex, n (%) | 182 (65.0) | 109 (58.3) | 0.143 |
| BMI, mean (SD), kg/m<sup>2</sup> | 24.5 (4.4) | 24.3 (4.1) | 0.621 |
| Recruited in Xi’an, n (%) | 179 (63.9) | 98 (52.4) | 0.013 |
| Illness duration, median (IQR), y | 10.0 (2.0-16.0) | - | - |
| Antipsychotic exposure, n (%) | 248 (88.6) | - | - |
| PANSS data available, n (%) | 172 (61.4) | - | - |
| PANSS total score, mean (SD) | 81.6 (19.4) | - | - |
| PSP data available, n (%) | 81 (28.9) | - | - |
| PSP score, mean (SD) | 46.9 (18.5) | - | - |
| SANS-S data available, n (%) | 81 (28.9) | - | - |
| SANS-S score, mean (SD) | 13.6 (5.2) | - | - |

*Note:* PSP and SANS-S scores were available for the same 81 participants, all recruited in Xi’an and classified as having long-term SCZ. Percentages for assessment availability use the full SCZ group as the denominator. P values for age and body mass index are from Welch t tests. P values for sex and recruitment site are from Pearson χ<sup>2</sup> tests. Abbreviations: BMI, body mass index. IQR, interquartile range. PANSS, Positive and Negative Syndrome Scale. PSP, Personal and Social Performance scale. SANS-S, summary score of the Scale for the Assessment of Negative Symptoms. SCZ, schizophrenia. SD, standard deviation.

Global principal component analysis (PCA) and permutational multivariate analysis of variance (PERMANOVA) indicated a modest but statistically significant overall shift in plasma cfRNA profiles between SCZ and HCs despite substantial interindividual overlap (*P* = 0.003, *R*² = 0.013; Fig. 1c). Covariate-adjusted differential expression analysis (controlling for age, sex, BMI, and center) identified 781 globally dysregulated transcripts (*FDR* < 0.05 and |*log_2_FC*| > 1), showing a marked asymmetry toward increased circulating abundance in SCZ (778 upregulated versus 3 downregulated; Fig. 1d and Table S3). High-abundance elevated transcripts included innate myeloid and chemotactic mediators (*S100A8*, *S100A9*, *FCGR3B*, *CXCL8*, *AQP9*), erythroid-associated *HBA2*, and *TMEM88B*, whereas the vault RNA *VTRNA1-2* was depleted (Fig. 1d). To capture coordinated transcriptional structure beyond single transcripts, weighted gene co-expression network analysis (WGCNA) partitioned the discovery transcriptome into four functional modules: Blue (platelet activation, cell–substrate adhesion, and actin cytoskeleton), Turquoise (membrane potential and synaptic signaling), Brown (neurodevelopment and cell fate), and Yellow (chromatin and nucleosome organization). In contrast to the predominance of upregulated individual transcripts, multivariable linear modeling revealed significant suppression of the Blue module eigengene in SCZ (adjusted difference = −0.020, 95% *CI*: −0.028 to −0.011, *FDR* = 2.23 × 10□□; Fig. 1e). Thus, widespread transcript elevation in SCZ plasma coexists with coordinated attenuation of a platelet–adhesion–cytoskeletal co-expression program.

Transcriptome-wide gene set enrichment analysis (GSEA) further defined this functional duality (Fig. 1f and Table S4). Positively enriched pathways reflected innate immune mobilization, including chemokine activity (*NES* = 2.35) and neutrophil chemotaxis (*NES* = 1.91) globally, as well as C–C chemokine receptor activity within the Blue module (*NES* = 1.89). Conversely, SCZ plasma exhibited negative enrichment across core machineries governing synaptic structure and intracellular homeostasis, including regulation of dendritic spine development (*NES* = −2.26), U2-type catalytic step 2 spliceosome (*NES* = −3.65), translation initiation factor activity (*NES* = −3.36), late endosome-to-lysosome transport (*NES* = −3.24), proton-transporting ATP synthase complex (*NES* = −3.16), and MHC class II protein complex (*NES* = −2.99; Fig. 1f). Within the Blue module, contractile actin filament bundle (*NES* = −3.05), platelet aggregation (*NES* = −2.71), platelet α-granule lumen (*NES* = −2.67), and integrin-mediated signaling (*NES* = −2.64) were coordinately suppressed (Fig. 1f). Together, the global SCZ plasma atlas pairs enhanced myeloid chemotactic signaling with broad downregulation of synaptic, RNA/protein-processing, endolysosomal, bioenergetic, and platelet–endothelial programs.

We assessed the consistency of these global alterations in the independent Tianjin cohort (*n* = 69; Fig. 1g). At the functional pathway level, 142 of the 208 Gene Ontology (GO) terms enriched in the discovery cohort (68.3%) reached significance in Tianjin, with 141 of these 142 shared pathways (99.3%) displaying concordant enrichment directions, including negative enrichment of platelet α-granule, retromer complex, and MHC protein complex gene sets (Fig. 1g and Tables S4 and S6). At the single-transcript level—where applying identical dual thresholds (*FDR* < 0.05 and |*log_2_FC*| > 1) across cohorts of unequal size is inherently conservative—97 of the 781 discovery altered transcripts (12.4%) also met significance in Tianjin, and all 97 changed in the same direction (Fig. 1g and Tables S3 and S5). These comparisons support cross-cohort consistency predominantly at the functional pathway level alongside a shared core of altered transcripts.

Stratifying the discovery cohort by clinical illness stage revealed a progressive expansion and reorganization of the circulating transcriptome, with 103 altered transcripts in FES (71 upregulated, 32 downregulated), 113 in MCS (110 upregulated, 3 downregulated), and 437 in LTS (431 upregulated, 6 downregulated; Fig. S1a and Table S3), yielding a cumulative atlas of 1,078 unique altered transcripts across overall and stage-specific contrasts. Module and pathway analyses separated stage-invariant baseline features from stage-associated shifts. Negative enrichment of MHC protein complex and platelet α-granule membrane pathways persisted across all three stages, and the Blue module eigengene was reduced in both FES (*FDR* = 0.020) and LTS (*FDR* = 0.001; Fig. S1b–c). By contrast, suppression of the synaptic- and membrane-potential-associated Turquoise module occurred selectively in minimally medicated FES patients (adjusted difference = −0.025, *FDR* = 0.011; Fig. S1b), accompanied by early positive enrichment of cytosolic large ribosomal subunit (*NES* = 2.49) and chromatin structural constituents (*NES* = 1.88). Conversely, intracellular trafficking and bioenergetic deficits emerged progressively during chronicity, with retromer complex depletion appearing in MCS (*NES* = −3.04) and intensifying in LTS (*NES* = −3.54) alongside late endosome-to-lysosome transport (*NES* = −3.07) and proton-transporting ATP synthase suppression (*NES* = −4.12; Fig. S1c and Table S7). In a sensitivity model additionally adjusting for chlorpromazine-equivalent antipsychotic dose at blood collection, the LTS comparison retained 100 altered transcripts (95 upregulated, 5 downregulated; Fig. S1d and Table S8), indicating that chronicity-associated cfRNA alterations persist after accounting for current medication dosage.

### Circulating cfRNA captures synaptic spine remodeling and coupled homeostatic programs in SCZ

To determine whether circulating cfRNA captures central neurobiological mechanisms implicated in SCZ, we interrogated our transcriptomic repertoire at two complementary levels: canonical cortical pyramidal-neuron spine machinery and transcriptome-wide intracellular homeostasis networks. Examining 34 key genes across four functional compartments of dendritic spine organization and maintenance revealed a compartmental divergence. Transcripts encoding secreted glial- and platelet-derived synaptogenic modulators-THBS1 (baseMean = 455), SPARC (1,107), and CLU (820)-were significantly depleted in SCZ (overall *log_2_FC* = -0.37, -0.49, and -0.28, respectively), with the sharpest reductions occurring during first-episode psychosis (FES *log_2_FC* = -1.09, -1.14, and -0.99; all *FDR* < 0.001; Fig. 2a). In contrast, transcripts encoding core postsynaptic density (PSD) scaffolds, glutamate receptor subunits, and dendritic spine regulators-including SHANK1 (*log_2_FC* = 0.68), SHANK3 (0.60), GRIN3A (0.53), NLGN1 (0.53), RELN (0.52), DISC1 (0.63), DTNBP1 (0.47), CAMK2B (0.63), SRGAP2C (0.61), and the upper-layer (L2/3) cortical pyramidal marker CUX2 (0.64)-were elevated in SCZ plasma, most prominently in overall and LTS comparisons. Components of Arp2/3-mediated actin nucleation (e.g., ARPC1A/1B/3/4, ACTR2, WASHC2A/2C/4/5) and clathrin-mediated presynaptic endocytosis (DNM1, CLTB) showed elevation alongside selective depletion of the adaptor subunit AP2M1 (FES *log_2_FC* = -0.41; LTS *log_2_FC* = -0.22; Fig. 2a). Because circulating cfRNA levels reflect both intracellular expression and vesicular shedding, this bidirectional pattern-depleted extracellular synaptogenic trophic support coupled with increased release of postsynaptic spine transcripts-points to active synaptic destabilization and enhanced shedding of dendritic transcripts into circulation. Cross-referencing our DEGs against prior SCZ genome-wide association studies (GWAS) recovered 14 genome-wide significant risk genes across protein-coding and noncoding biotypes (Fig. S2a and Table S9)^2,16^, led by high-abundance neurogranin (NRGN; baseMean = 2,346, FES *log_2_FC* = -1.09, *FDR* < 0.001), MHC class I gene HLA-B (LTS *log_2_FC* = -1.03), AS3MT, FMC1, SULT6B1, risk lncRNAs (LINC00678, GUSBP2), and ANKRD45, which was robustly upregulated across all four clinical contrasts (*log_2_FC* = 1.11-1.63). Furthermore, 67 DEGs overlapped with published postmortem SCZ brain (64 genes, including 51 from PsychENCODE cortical profiles) and peripheral blood (3 genes: CRISP3, MMP8, AQP9) transcriptomes (Fig. S2b and Table S10)^17^. Among the 25 brain-overlap transcripts with baseMean > 10, the neuroinflammatory alarmins S100A8 and S100A9, cerebrovascular interferon-induced transmembrane protein FCGR3B, IFITM1, and more modestly the mitochondrial glutamate-pyruvate transaminase GPT2 and RPGR, were higher in SCZ plasma and carried prior post-mortem cortical estimates of the same sign. Two genes could not be counted as concordant: NOL4 was reported with opposite signs by two post-mortem studies, and YJEFN3 was named without an effect size. The 12 additional brain-overlap lncRNAs (baseMean 2.0-6.5) were all higher in plasma, but only 4 of the 12 had a concordant cortical direction (LINC02525, LPP-AS2, ENSG00000264596 and ST7-OT4), whereas LINC02473 and LINC01299 were discordant. By contrast, the cytoskeletal-integrin hubs FLNA, VCL, ITGB3, ITGA2B and THBS1, together with the mitochondrial trafficking adaptor TRAK2, exhibited inverse plasma-versus-cortex directions, consistent with compartment-specific retention versus release (Fig. S2b).

**Fig. 2.**
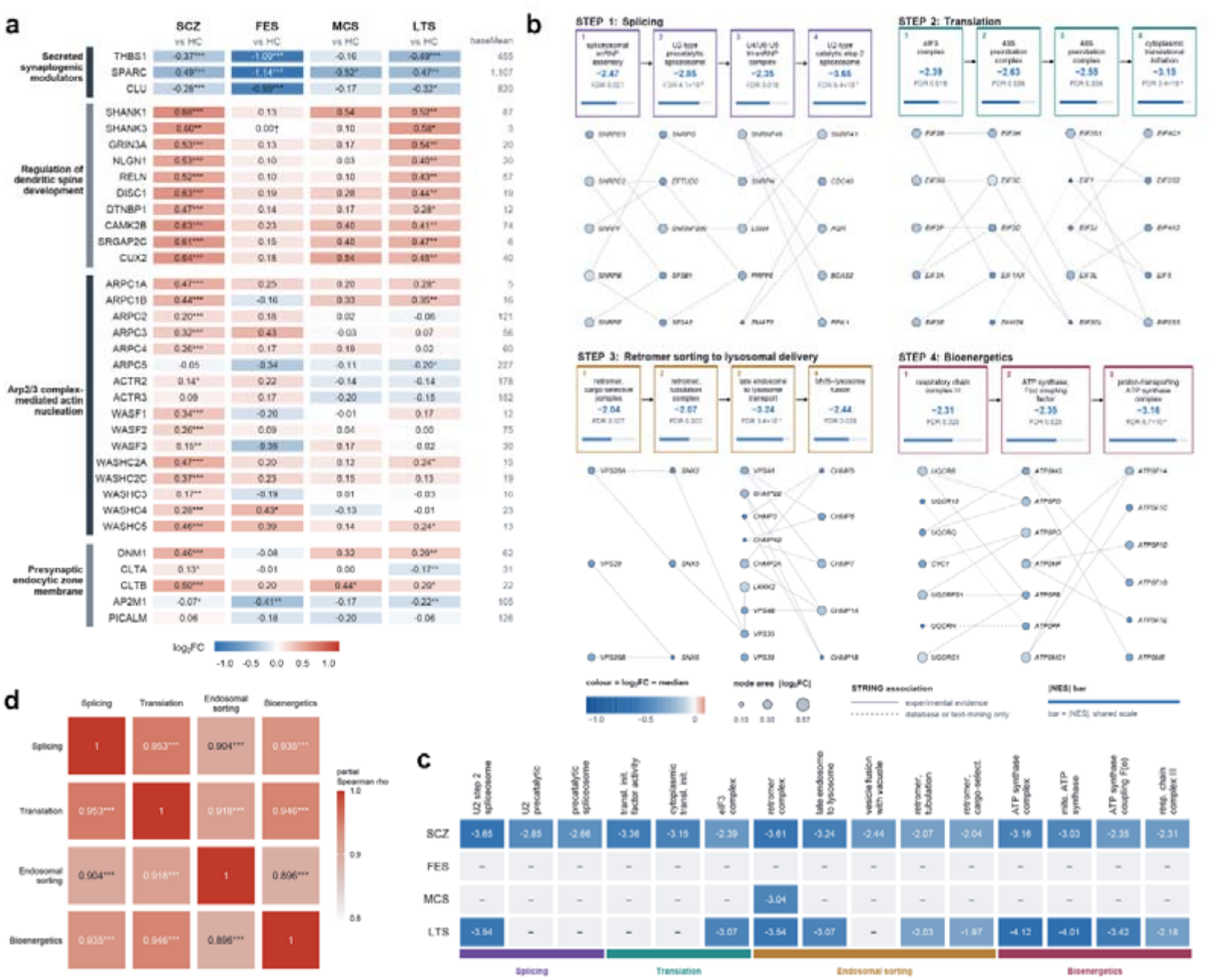
Coordinated down-regulation of a cortical pyramidal-neuron spine programme and four coupled pathway modules in schizophrenia. **a** The 34 genes of the cortical pyramidal-neuron spine programme, in four functional blocks, across the four contrasts. Cell fill and the printed number give the DESeq2 log_2_FC; asterisks indicate FDR thresholds (* < 0.05, ** < 0.01, *** < 0.001); baseMean is given as a number only. **b** Four modules of the genome-wide GSEA, each resolved into the GO steps that define it (1–4, left to right) and their leading-edge genes (20 protein-coding genes per module, ordered by STRING degree). Each box gives the NES and FDR of that step; the bar beneath is |NES| on a scale shared by all panels, a full slot being 3.70, just beyond the strongest step (3.65). Arrows follow the GO hierarchy. Lines are STRING v12.5 associations with combined score ≥ 700 (72 of the 621 pairs among the 80 genes drawn); solid, at least one experimental channel; dashed, database or text mining only. **c** NES of each anchor term in the four contrasts. Only terms meeting the significance threshold are annotated with NES values, dashes are not; blue, lower in cases. **d** Partial Spearman correlation between module scores (n = 467), adjusted for group, age, sex, BMI and site; P values were BH-adjusted across the six pairwise correlations (*** FDR < 0.001).

To uncover the intracellular mechanisms governing these transcriptomic shifts, we constructed a pathway topology network by linking enriched GO terms from the global SCZ-HC comparison whose leading-edge gene sets shared a Jaccard similarity ≥0.15. Connected components converged on four fundamental, sequential pillars of cellular homeostasis: (1) nuclear RNA splicing, (2) cytoplasmic translation initiation, (3) retromer-mediated endosomal sorting to lysosomal delivery, and (4) mitochondrial oxidative bioenergetics (Fig. 2b-c). Across the overall cohort, anchor terms for all four programs exhibited profound negative enrichment: spliceosomal snRNP assembly (*NES* = -2.47), U2-type precatalytic spliceosome (-2.85), U4/U6.U5 tri-snRNP (-2.35), and U2-type catalytic step 2 spliceosome (-3.65; *FDR* = 9.4 × 10□□); eukaryotic translation initiation factor 3 (eIF3) complex (-2.39), 43S/48S preinitiation complexes (-2.63 / -2.55), and cytoplasmic translational initiation (-3.15; *FDR* = 3.4 × 10□□); retromer cargo-selective and tubulation complexes (-2.04 / -2.07; overall retromer complex *NES* = -3.61), late endosome-to-lysosome transport (-3.24; *FDR* = 3.4 × 10□□), and multivesicular body (MVB)-lysosome fusion (-2.44); and respiratory chain complex III (-2.31), ATP synthase F(o) coupling factor (-2.35), and proton-transporting ATP synthase complex (-3.16; *FDR* = 6.7 × 10□□). Across illness stages, retromer depletion emerged in MCS (-3.04) and expanded in LTS to encompass coordinated suppression of U2 catalytic splicing (-3.54), eIF3 translation initiation (-3.07), retromer and endolysosomal transport (-3.54 and -3.07), and mitochondrial ATP synthase coupling (-3.42; Fig 2c).

Mapping high-confidence STRING protein-protein interactions (combined score ≥700) among leading-edge genes resolved the granular molecular machinery anchoring each program (Fig. 2b and Fig. S2c-f). The splicing module was anchored by core snRNP core polypeptides (SNRPD2, SNRPD3, SNRPB, SNRPE, SNRPF, SNRPG, SNRPA1) and catalytic spliceosome factors including the established SCZ GWAS risk gene SF3B1 alongside SF3A2, PRPF8, EFTUD2, and SNRNP200 (Fig. 2b and Fig. S2c). The translation module centered on the multi-subunit eIF3 scaffold (EIF3A-J), preinitiation factors (EIF2S1-3, EIF4G1, EIF4A2, EIF5), nuclear cap-binding proteins (NCBP1, NCBP2), and YBX1 (Fig. 2b and Fig. S2d). Crucially, the endosomal sorting module integrated the cargo-selective retromer trimer (VPS35, VPS26A, VPS26B, VPS29) and sorting nexins (SNX2, SNX5, SNX6) with ESCRT-I/III multivesicular body scission components (TSG101, HGS, CHMP1A/1B/2A/2B/3/4B/5/6/7, VPS4A, VPS4B) and neurodegeneration-linked trafficking kinase LRRK2, with HNRNPU serving as a shared molecular bridge linking translation initiation and endosomal sorting networks (Fig. 2b and Fig. S2d-e). The bioenergetics module encompassed ubiquinol-cytochrome c reductase subunits (UQCRB, UQCRC1, UQCRFS1, CYC1) and 15 F1Fo-ATP synthase subunits (e.g., ATP5F1A-E, ATP5PD, ATP5PO, ATP5MG, ATP5MC1; Fig. 2b and Fig. S2f).

Evaluating sample-level single-sample GSEA (ssGSEA) scores across all 467 discovery participants revealed remarkably tight positive covariation among all four intracellular programs after adjusting for diagnosis, age, sex, BMI, and recruitment site (partial Spearman ρ = 0.896-0.953, all six pairwise comparisons *FDR* < 0.001; Fig. 2d). RNA splicing and translation initiation exhibited near-unity coupling (ρ = 0.953), and both strongly tracked with bioenergetics (ρ = 0.935 and 0.946) and endosomal sorting (ρ = 0.904 and 0.918; Fig. 2d). Biologically, this tightly synchronized four-tier continuum links defective nuclear RNA maturation and protein synthesis with impaired retromer-dependent receptor recycling, stalled MVB-lysosome degradation-which favors compensatory extracellular vesicle/exosome extrusion into plasma-and mitochondrial bioenergetic failure, providing a unified cellular mechanism underlying the synaptic and systemic cfRNA signatures in SCZ.

### Tissue deconvolution resolves opposing brain dynamics and brain-periphery axes in SCZ

Because plasma cfRNA integrates transcriptional inputs from both central and peripheral organs, we next applied BayesPrism deconvolution using GTEx v8 tissue references across the 467 discovery participants (Fig. 3a and Table S11). To test whether regional brain heterogeneity is obscured when CNS structures are treated as a single compartment, we compared a primary 28-tissue reference-which resolved cortical, subcortical, and cerebellar/spinal CNS regions alongside 25 peripheral tissue categories-against a secondary 27-tissue sensitivity reference that pooled non-cortical CNS regions (Fig. S3a-c). Group differences in relative tissue contributions (θ) were evaluated using logit-transformed propeller t-tests with BH correction across tissues.

**Fig. 3.**
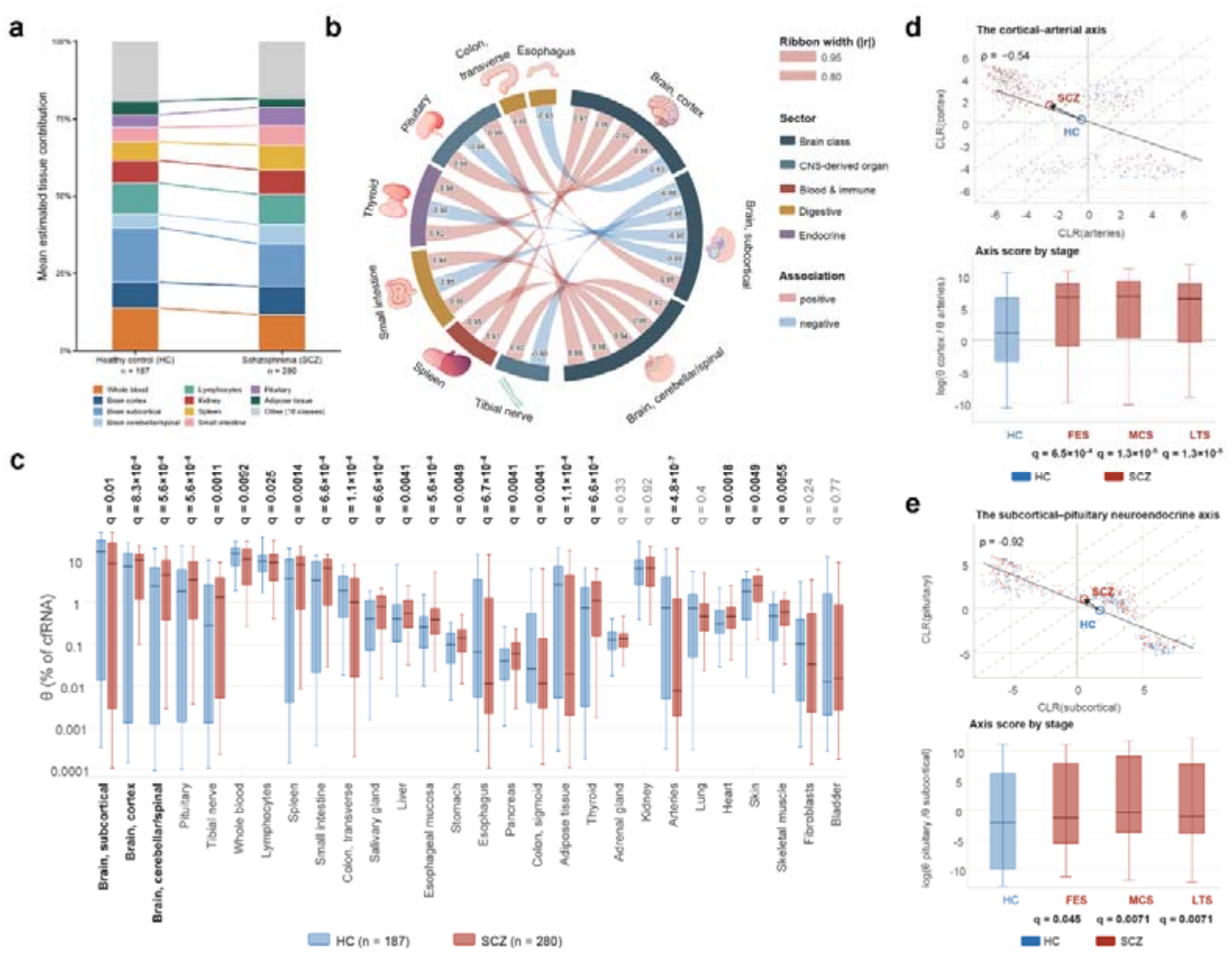
A brain-body redistribution of plasma cfRNA in schizophrenia, organised along a cortical–arterial and a subcortical-pituitary axis. **a** Mean estimated tissue contribution in HC (n = 187) and SCZ (n = 280). Ten tissues are labelled and the remaining 18 are pooled. **b** Aitchison association between each brain class (cortex, subcortical, cerebellar/spinal) and its five strongest body partners; ribbon width scales with association strength. **c** Each of the 28 tissues as a pair of box plots, HC in blue and SCZ in red. The y axis is θ (% of cfRNA) on a common log_10_ scale, shared by all tissues. Box, interquartile range; line, median; whiskers, most extreme observation within 1.5 × the log_10_-scale interquartile range, the quartiles themselves computed on θ. The figure labels the FDR values as q. Propeller P values were BH-adjusted across the 28 tissues (bold labels, FDR < 0.05; gray labels, FDR ≥ 0.05). **d** Cortical–arterial axis, A = log(θ_cortex/θ_arteries). Top: CLR of each tissue in HC (blue) and SCZ (red); dashed lines, contours of constant A; grey line, least-squares fit in HC (ρ = −0.54). Bottom: axis score by stage; the displayed q values are BH-adjusted P values from the unadjusted group comparisons, with correction across the overall and three stage comparisons. **e** Pituitary-to-subcortical axis, A = log(θ_pituitary/θ_subcortical); same layout (ρ = −0.92 in HC).

In the overall SCZ-HC comparison using the three-region CNS reference, 23 of 28 tissue contributions differed significantly at *FDR* < 0.05 (15 elevated and 8 reduced in SCZ; Fig. 3c and Table S13). Strikingly, regional CNS deconvolution uncovered opposing directional shifts within the brain: subcortical contributions were markedly reduced by half in SCZ (median θ, 8.55% vs. 17.13% in HCs, *FDR* = 0.0105), whereas cortical contributions (10.56% vs. 7.37%, *FDR* = 0.0008) and cerebellar/spinal contributions (4.58% vs. 2.49%, *FDR* = 0.0006) were significantly elevated (Fig. 3a,c). Simultaneously, peripheral organ deconvolution revealed profound systemic remodeling across neuroendocrine, metabolic, digestive, and vascular compartments: SCZ patients exhibited significantly higher relative contributions from the pituitary gland (*FDR* = 0.0006), liver (*FDR* = 0.0041), skeletal muscle (*FDR* = 0.0055), small intestine (*FDR* = 0.0007), transverse and sigmoid colon (*FDR* = 0.0001 and 0.0041), contrasted by a nearly 100-fold depletion of arterial vascular contributions (median θ, 0.0078% vs. 0.765%, *FDR* = 4.78 × 10□□) alongside lower whole-blood (*FDR* = 0.0092), lymphocyte (*FDR* = 0.025), spleen (*FDR* = 0.0014), and adipose tissue (*FDR* = 0.0001) estimates (Fig. 3c). All seven primary central and peripheral highlights (subcortical, cortical, cerebellar/spinal, arterial, pituitary, liver, and skeletal muscle) remained statistically significant after multivariable adjustment for age, sex, BMI, and recruitment center, with 22 of 23 hits also replicated under arcsine-square-root transformation (Table S11).

Comparison with the two-category CNS reference demonstrated the critical importance of regional brain resolution (Fig. S3a-c): when subcortical and cerebellar/spinal regions were pooled into a single non-cortical category, the composite non-cortical estimate was lower in SCZ (median, 4.60% vs. 10.26%, *FDR* = 0.0224) while cortical estimates remained elevated (15.54% vs. 12.70%, *FDR* = 0.0110; Fig. S3c and Table S11), completely masking the opposing elevation of cerebellar/spinal signals. Nonparametric Mann-Whitney sensitivity tests on untransformed proportions corroborated 21 of 23 three-category and 18 of 22 two-category findings, though cortical p-values were more conservative under rank-based testing (*FDR* = 0.0578 and 0.138) due to compositional skewness (Table S12).

Across illness stages, covariate-adjusted three-category models resolved 2, 3, and 22 significantly altered tissue contributions in FES, MCS, and LTS, respectively (4, 24, and 20 before adjustment; Table S13), mirroring the progressive expansion of transcriptomic dysregulation in chronic illness.

Crucially, the three regional CNS source estimates exhibited opposing, biologically coherent associations with clinical symptom severity and real-world functioning in SCZ (Table S14). Among long-term patients with comprehensive functional and negative-symptom assessments (n = 81), better social functioning on the Personal and Social Performance (PSP) scale correlated strongly with higher cortical (Spearman ρ = 0.505, *FDR* < 0.001) and cerebellar/spinal (ρ = 0.477, *FDR* < 0.001) contributions but lower subcortical contributions (ρ = -0.525, *FDR* < 0.001). Conversely, greater negative symptom burden (SANS-S; n = 81) tracked with lower cortical (ρ = -0.288, *FDR* < 0.05) and cerebellar/spinal (ρ = -0.312, *FDR* < 0.05) estimates and higher subcortical estimates (ρ = 0.349, *FDR* < 0.05). Across the broader cohort with PANSS assessments (n = 172), acute positive symptom severity correlated positively with cortical (ρ = 0.198, *FDR* < 0.05) and cerebellar/spinal (ρ = 0.209, *FDR* < 0.05) contributions (subcortical ρ = -0.178, *FDR* = 0.0625). Thus, regional CNS cfRNA signatures capture clinically meaningful variance across psychotic, negative, and functional dimensions. To map inter-organ coupling while accounting for compositional closure, we computed Pearson correlations among centered log-ratio (CLR)-transformed tissue estimates (Fig. 3b, Fig. S3b, and Table S15) and systematically screened pairwise log ratios for diagnostic balances. Chord diagrams revealed extensive coupling between the three CNS compartments and endocrine (pituitary, thyroid), digestive (colon, small intestine, esophagus), and immune/vascular (spleen, tibial nerve) tissues (|*r*| = 0.85-0.99; Fig. 3b), as well as between cortex, skeletal muscle, and skin in the two-category reference (Fig. S3b). Screening all 25 cortical-peripheral log ratios identified the cortical-to-arterial log ratio, A = log(θ_cortex / θ_arteries), as the primary neurovascular balance distinguishing SCZ from HCs (Fig. 3d). This balance was markedly elevated in SCZ under both the three-category reference (Cohen’s *d* = 0.539, 95% bootstrap *CI*: 0.341-0.736, *FDR* = 8.29 × 10□□; candidate-set permutation *P* = 5.0 × 10□□; Table S16) and the two-category reference (*d* = 0.546, *FDR* = 5.37 × 10□□), and remained robustly elevated across FES (*FDR* = 6.5 × 10□□), MCS (*FDR* = 1.3 × 10□□), and LTS (*FDR* = 1.3 × 10□□) both before and after covariate adjustment (Fig. 3d, bottom).

Similarly, screening 74 non-cortical balances nominated the pituitary-to-subcortical log ratio, A = log(θ_pituitary / θ_subcortical), as a signature neuroendocrine axis elevated in SCZ (Cohen’s *d* = 0.331, 95% bootstrap *CI*: 0.135-0.512, *FDR* = 0.0020; candidate-set permutation *P* = 0.00885; Fig. 3e). While unadjusted elevations were present across all stages (FES *FDR* = 0.0450, MCS *FDR* = 0.0071, LTS *FDR* = 0.0071; Fig. 3e, bottom), covariate-adjusted differences were most pronounced in the overall cohort (*FDR* = 8.44 × 10□□) and long-term illness (*FDR* = 0.0011; FES *FDR* = 0.0836, MCS *FDR* = 0.0888). Within HCs, CLR coordinates demonstrated strong inverse baseline coupling between cortical and arterial signals (Spearman ρ = -0.537) and between pituitary and subcortical signals (ρ = -0.925; Fig. 3d-e, top), against which SCZ patients shifted systematically toward higher cortical-to-arterial and pituitary-to-subcortical ratios. Across individuals, these two axes were strongly correlated (Spearman ρ = 0.887), and regressing out the cortical-to-arterial component inverted the residual pituitary-to-subcortical difference (*t* = -2.51, *FDR* = 0.0413), indicating that neurovascular and neuroendocrine shifts share a coordinated systemic variance component in SCZ.

### A 47-gene cfRNA panel enables noninvasive diagnosis and symptom profiling in SCZ

To translate our plasma cfRNA atlas into an objective diagnostic tool, we trained an elastic-net logistic regression classifier using cfRNA expression profiles alone in the discovery cohort (280 SCZ and 187 HCs). Across 10 repeats of stratified fivefold nested cross-validation, the classifier achieved high internal diagnostic accuracy with a mean out-of-fold AUC of 0.909 ± 0.007 (mean ± SD; Fig. 4a). Crucially, when the full 239-gene model refitted on the complete discovery cohort was locked and applied directly to the independent Tianjin validation cohort (39 SCZ and 30 HCs), it maintained an external AUC of 0.902 (95% bootstrap *CI*: 0.817-0.959; Fig. 4b), demonstrating strong cross-center generalizability.

**Fig. 4.**
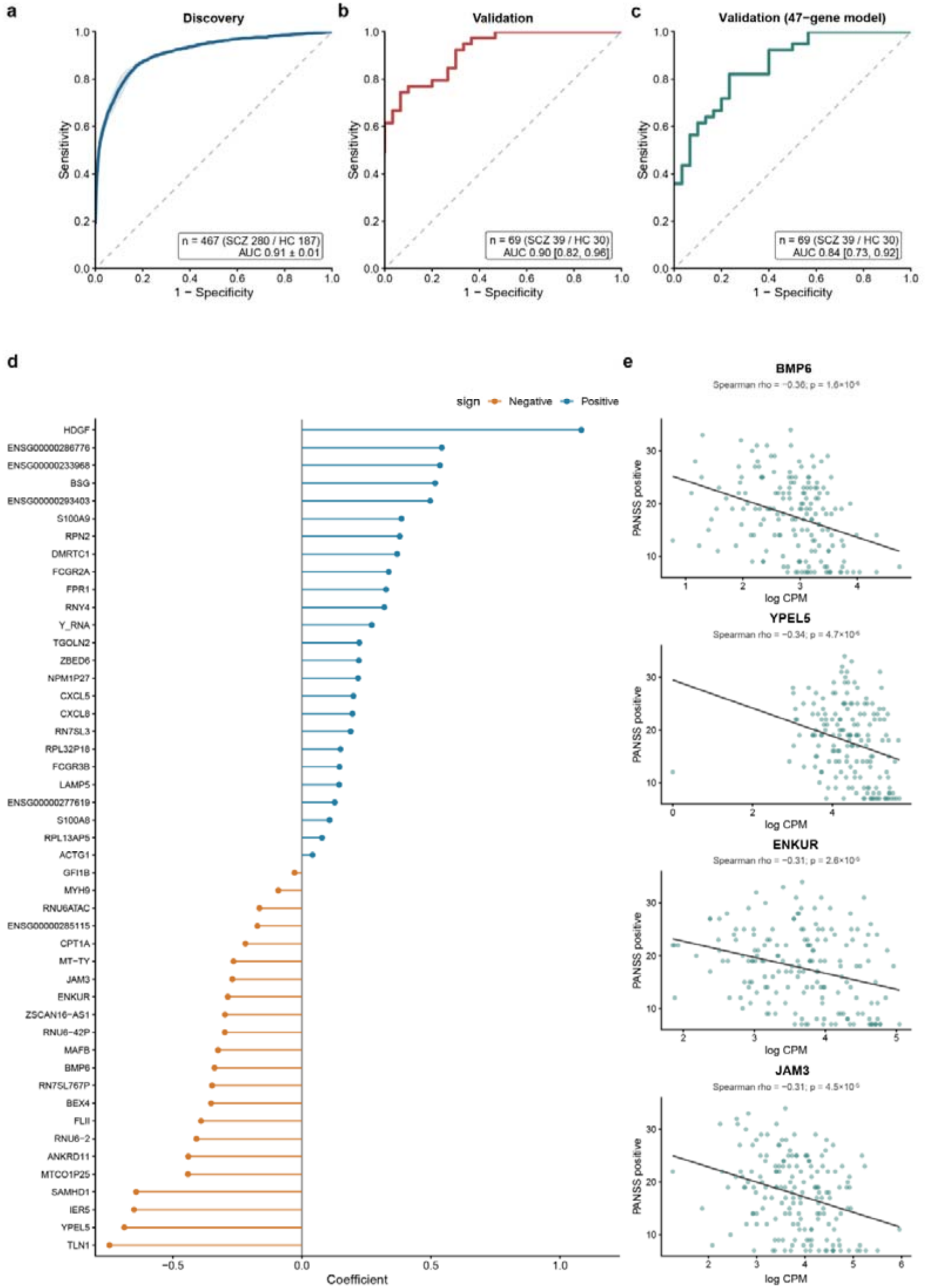
Performance of the cfRNA classifier and 47-gene panel. **a** Receiver operating characteristic (ROC) curve for the full cfRNA model in the Discovery cohort (n = 467; 280 participants with schizophrenia and 187 healthy controls), based on 10 repeats of fivefold nested cross-validation. The line shows the mean curve, and shading denotes ±1 standard deviation across repeats. **b** ROC curve for the full model in the independent Tianjin validation cohort (n = 69; 39 participants with schizophrenia and 30 healthy controls). **c** ROC curve for the 47-gene model in the same validation cohort. AUC annotations in B and C include 95% bootstrap confidence intervals. **d** Elastic-net coefficients of the 47-gene model fitted in the Discovery cohort. **e** Expression (log CPM) of the four panel genes with |Spearman’s ρ| > 0.30 for PANSS positive scores in discovery participants with schizophrenia (n = 172). Gene-specific ρ and unadjusted P values are shown above each scatter plot; lines show linear fits. AUC, area under the ROC curve. cfRNA, cell-free RNA. CI, confidence interval. CPM, counts per million. PANSS, Positive and Negative Syndrome Scale.

Evaluating out-of-fold predictions across clinical stages confirmed that diagnostic discrimination was consistently high from illness onset through chronicity: the full model achieved mean AUCs of 0.92 ± 0.01 for minimally medicated FES, 0.90 ± 0.01 for MCS, and 0.91 ± 0.01 for LTS relative to discovery HCs (Fig. S4). Thus, plasma cfRNA signatures accurately identify SCZ even at the first psychotic episode prior to prolonged antipsychotic exposure.

A central insight of our study, we distilled a parsimonious 47-gene panel comprising transcripts selected in ≥80% of outer cross-validation fits (25 with positive weights and 22 with negative weights; Fig. 4d and Table S17). Despite an 80% reduction in feature count, this 47-gene panel achieved an external validation AUC of 0.838 (95% bootstrap CI: 0.730-0.920) in the independent validation cohort (Fig. 4c). The panel included immune, vascular, mitochondrial and platelet-cytoskeletal genes represented in the atlas-level analyses (Fig. 4d).

Finally, linking the 47-gene panel to clinical symptom dimensions within discovery SCZ patients revealed significant associations with psychosis severity and functional outcomes (Table S18). Fourteen panel genes correlated significantly with PANSS positive symptom scores (n = 172, *FDR* < 0.05), including BMP6, YPEL5, ENKUR and JAM3 (ρ = -0.306 to -0.357; Fig.4e). Moreover, 18 and 28 of the 47 panel genes were significantly associated with negative symptom burden (SANS-S) and real-world social functioning (PSP; n = 81 each; Table S18), confirming that the diagnostic panel captures biologically and clinically informative disease variance.

## Discussion

In this multicenter study of 536 participants, we established a comprehensive plasma cfRNA atlas of SCZ spanning first-episode, mid-course, and long-term illness, and evaluated its core molecular and discriminative properties in an independent cohort. Our findings advance the field across four dimensions: (i) we delineate a global and stage-resolved circulating transcriptome of SCZ—coupling innate myeloid chemotaxis with platelet–cytoskeletal and MHC-II suppression—whose core functional pathways replicate extensively in the external Tianjin cohort (142 of 208 discovery GO terms, with 141 of 142 concordant in direction, alongside 97 shared directionally concordant transcripts); (ii) we show that plasma cfRNA non-invasively captures bidirectional perturbations in cortical pyramidal-neuron synaptic compartments embedded within a tightly covarying four-tier intracellular homeostasis continuum (RNA splicing, translation initiation, retromer/endolysosomal sorting, and mitochondrial bioenergetics); (iii) by applying multi-resolution GTEx deconvolution and compositional log-ratio modeling, we uncover opposing regional CNS contributions (attenuated subcortical vs. elevated cortical and cerebellar/spinal signals) alongside elevated hepatic, muscular, and pituitary inputs, defining reproducible cortical-to-arterial and pituitary-to-subcortical brain–body axes; and (iv) we distill these signatures into a 239-gene classifier (external AUC = 0.902) and a compact 47-gene panel (external AUC = 0.838) that distinguish SCZ from controls across illness stages and track clinical symptom severity.

A central insight of our study is that peripheral plasma cfRNA captures established genetic and postmortem neuropathology while revealing compartment-specific release dynamics in living patients. We recovered 14 GWAS risk genes-including high-abundance postsynaptic calmodulin-binding protein NRGN, HLA-B, AS3MT, and pan-stage upregulated ANKRD45-alongside 64 genes previously implicated in postmortem SCZ cortex^2,16,17^. Within the cortical pyramidal-neuron spine program, we observed a striking divergence between depleted extracellular synaptogenic modulators (THBS1, SPARC, CLU)-most pronounced in first-episode patients-and elevated circulating transcripts of postsynaptic scaffolds and glutamate receptors (SHANK1/3, GRIN3A, NLGN1, RELN, DISC1, CUX2). Whereas postmortem histological and bulk cortical studies consistently document reduced layer-3 pyramidal dendritic spine density in SCZ^18–20^, plasma cfRNA measures the net balance of transcriptional synthesis and extracellular release. Deficient astrocyte- and platelet-derived synaptogenic trophic factors (THBS1, SPARC) coupled with active synaptic pruning and membrane destabilization provide a compelling biological explanation for the heightened shedding of postsynaptic transcripts into circulation. Blood-based gene expression differences have also been reported in first-episode psychosis^21^. In parallel, stage-resolved analyses revealed that suppression of the Turquoise synaptic/membrane-potential module occurs selectively during first-episode psychosis, whereas retromer trafficking and mitochondrial ATP synthase deficits accumulate progressively in mid-course and long-term illness.

Beyond individual synaptic genes, our pathway topology network unveiled a synchronized four-tier intracellular cascade linking U2 spliceosomal arrest (anchored by GWAS risk factor SF3B1 and core snRNPs), eIF3/eIF2 translation initiation suppression, retromer (VPS35/VPS26A/B/VPS29) and ESCRT (TSG101/HGS/CHMP) endolysosomal trafficking block, and F1Fo-ATP synthase bioenergetic failure (partial Spearman ρ = 0.896-0.953). Dendritic spine maintenance and synaptic plasticity are exceptionally demanding of local RNA splicing, activity-dependent protein translation, endosomal receptor recycling, and mitochondrial ATP supply^22–24^. Our in vivo cfRNA findings directly mirror PsychENCODE postmortem discoveries of pervasive isoform-level splicing dysregulation in SCZ cortex^17^ and genetic convergence on endolysosomal and actin cytoskeletal remodeling^25^. These observations provide context for the covariation of splicing, translation initiation, endosomal sorting, and bioenergetic cfRNA signatures in our cohort. Crucially, this four-tier continuum also provides a mechanistic rationale for the structure of the SCZ cfRNA landscape itself: when retromer-mediated retrograde recycling and ESCRT-dependent multivesicular body-to-lysosome fusion are simultaneously compromised, undegraded intracellular RNA cargo is shunted toward exosomal and microvesicular secretion, driving the asymmetric predominance of upregulated transcripts observed in patient plasma.

To dissect the anatomical origins of the circulating transcriptome, we adapted BayesPrism^26^ to deconvolve GTEx tissue contributions and systematically compared two CNS reference resolutions^5,6,13,15^. A key methodological and biological finding is that pooling non-cortical brain structures obscures opposing regional CNS dynamics: our three-region CNS reference resolved a 50% reduction in subcortical contributions alongside significant elevations in cortical and cerebellar/spinal contributions in SCZ-a regional dissociation that was masked when non-cortical regions were collapsed. Crucially, these inferred CNS contributions tracked in opposite directions with real-world social functioning (PSP) and negative symptoms (SANS-S), aligning with cortico-striato-cerebellar circuit models of psychosis and negative symptom pathology. Concurrently, peripheral deconvolution revealed elevated contributions from the liver, skeletal muscle, digestive tract, and pituitary gland alongside suppressed arterial and whole-blood signals, demonstrating that SCZ involves coordinated transcriptional remodeling across metabolic, muscular, and neuroendocrine organs.

Using compositional log-ratio analysis to overcome closure bias, we distilled brain-periphery covariation into two reproducible diagnostic balances: a stage-invariant elevation of the cortical-to-arterial log ratio and a chronicity-linked elevation of the pituitary-to-subcortical log ratio. The pronounced depletion of arterial endothelial/vascular transcripts-reflected both in the cortical-to-arterial ratio and in the suppression of Blue-module integrin and tight-junction adhesion genes (JAM3, TLN1, FLNA, VCL) alongside elevated cerebrovascular IFITM1-converges with growing evidence of blood-brain barrier breakdown and neurovascular unit dysfunction in SCZ^27,28^. Meanwhile, the elevated pituitary-to-subcortical balance in overall and chronic SCZ aligns with hypothalamic-pituitary-adrenal (HPA) and neuroendocrine axis hyperactivity. The pituitary-to-subcortical cfRNA ratio was higher in schizophrenia in the overall and long-term comparisons and was positively correlated with the cortical-to-arterial axis across participants (Spearman ρ = 0.887). A previous study of chronically treated patients with schizophrenia found higher plasma ACTH but no significant difference in plasma cortisol^29^. Paired cfRNA and hormone measurements could help determine whether the pituitary-to-subcortical cfRNA ratio is associated with hypothalamic-pituitary-adrenal axis function.

From a translational perspective, our elastic-net classifier achieved an external AUC of 0.902 (239-gene model) and 0.838 (streamlined 47-gene panel) in the independent validation cohort, with internal out-of-fold AUCs exceeding 0.90 across first-episode, mid-course, and long-term stages. The 47-gene panel integrates biologically diverse markers spanning neurotrophic/metabolic regulation (HDGF, BMP6, CPT1A), vascular barrier integrity (JAM3, BSG), cortical interneurons (LAMP5), platelet-cytoskeletal dynamics (TLN1, MYH9, ACTG1, YPEL5), and myeloid chemotaxis (S100A8/A9, CXCL5/8). Notably, plasma cfRNA levels of BMP6, YPEL5, ENKUR, and JAM3 correlated inversely with acute positive symptom severity (PANSS positive scores), consistent with prior reports of junctional adhesion molecule-C (JAM3) regulating neutrophil transendothelial migration^30^ and reduced circulating BMP6 protein in chronic SCZ^31^. While case-control designs can overestimate positive predictive value relative to real-world psychiatric settings with overlapping differential diagnoses and lower disease prevalence^32–35^, the high accuracy observed in minimally medicated first-episode patients underscores the promise of this compact 47-gene panel as a candidate targeted liquid biopsy assay.

Several limitations warrant consideration and define directions for future investigation. First, although our cross-sectional design spans three clinical stages and incorporates chlorpromazine-equivalent dose sensitivity analyses, longitudinal within-individual cohorts following medication-naive first-episode patients through treatment are needed to definitively disentangle intrinsic disease progression from chronic cumulative psychotropic exposure. Second, while reference-based deconvolution and compositional log ratios provide robust relative estimates of tissue contributions, circulating cfRNA fractions are shaped by differential cellular shedding, ribonuclease stability, and blood-brain barrier permeability; future integration of synthetic RNA spike-ins for absolute volumetric quantification, paired neuroimaging, and single-cell brain-vascular atlases will further refine source attribution. Third, prospective multicenter trials including clinical high-risk (CHR) individuals and psychiatric comparators (e.g., bipolar disorder and major depressive disorder) will be essential to establish clinical specificity and real-world diagnostic utility.

## Methods

### Study design and participants

This multicenter cross-sectional study included a discovery cohort of 467 participants recruited in Xi’an and Zhengzhou, China, comprising 280 patients with SCZ and 187 HCs. An independent cohort recruited in Tianjin, China, comprised 39 patients with SCZ and 30 HCs. Participants were recruited between May 2023 and December 2025. Eligible patients were recruited consecutively from inpatient services and diagnosed by trained psychiatrists using the Structured Clinical Interview for the Diagnostic and Statistical Manual of Mental Disorders, Fifth Edition (DSM-5). HCs were recruited from the community in the same geographic areas and had no current or lifetime psychiatric disorder.

General exclusion criteria were acute infection or active systemic inflammatory disease, autoimmune disease, malignancy, severe neurological disease, major unstable medical illness, current substance use disorder, pregnancy or lactation, and inability to complete study procedures. Additional exclusions for patients included schizoaffective disorder, bipolar disorder, major depressive disorder with psychotic features, premorbid intellectual disability or a major neurodevelopmental disorder, dementia or another major neurocognitive disorder, moderate-to-severe traumatic brain injury, and conditions that precluded reliable clinical assessment. The study was approved by the Ethics Committee of Xi’an Jiaotong University (XJTU1AF2021LSK-054 and XJTU1AF2025LSYY-368) and conducted in accordance with the Declaration of Helsinki. Written informed consent was obtained from participants or their legally authorized representatives.

Illness duration was defined as the interval from first onset of psychotic symptoms to enrollment. The discovery cohort included 62 patients with first-episode SCZ (FES), 72 with mid-course SCZ (MCS), and 146 with long-term SCZ (LTS). FES required first contact with mental health services, an illness duration of ≤1 year, and cumulative lifetime antipsychotic exposure of ≤28 days. MCS and LTS were defined by illness durations of >1 to <10 years and ≥10 years, respectively. Stage-stratified differential expression analyses used the respective frequency-matched HC subsets. Tissue-source and classifier analyses by illness stage used the same 187 discovery HCs for each comparison.

### Clinical assessments

Demographic and clinical information was obtained through structured interviews and medical record review. Daily antipsychotic doses at blood collection were converted to chlorpromazine equivalents using the minimum effective dose method^36^. Symptom severity was assessed using the Positive and Negative Syndrome Scale (PANSS)^37^ and the summary score of the Scale for the Assessment of Negative Symptoms (SANS-S). Social functioning was assessed using the Personal and Social Performance scale (PSP). Validated Chinese versions were used. PANSS ratings were obtained from medical records, and PSP and SANS-S assessments were performed by trained raters within 7 days of blood collection. Linked PANSS and molecular data were available for 172 patients. PSP and SANS-S scores were available for the same 81 patients with LTS recruited in Xi’an. Analyses used participants with available linked data for the relevant scale.

### Plasma collection and cfRNA sequencing

Approximately 5 mL of venous blood was collected into K□EDTA tubes between 07:00 and 09:00 after an overnight fast of at least 8 h. Samples were maintained at 4 °C and processed within 1 h. Plasma was separated by centrifugation at 2000 × g for 10 min at 4 °C, transferred without disturbing the buffy coat, and stored in 400-μL RNase-free aliquots at -80 °C when archived. Time to centrifugation and freeze-thaw cycles were recorded.

Plasma cfRNA was extracted from 200 μL of plasma using RNApure Circulating Reagent (Cwbiotech, CW2281S) at a plasma-to-reagent ratio of 1:3. Following chloroform phase separation and centrifugation at 12,000 × g for 20 min at 4 °C, the aqueous phase was recovered. RNA was precipitated with isopropanol and 3 μL of glycogen carrier (Biosharp, BL154A), washed with 75% ethanol, and resuspended in 30 μL of RNase-free water. Libraries were prepared from 2 ng of RNA using the Fast RNA-seq Lib Prep Kit V2 (ABclonal, RK20306) and depleted of ribosomal RNA using FastSelect rRNA Kit (Human) (Vazyme, N4602). Libraries were prepared with unique dual indexes, quantified using the RobustDye 1 x dsDNA HS Assay Kit (GeneCodex; N107), and checked for fragment size with a Q-seq 400 bioanalyzer. Equimolar pools were sequenced on the DNBSEQ-T7 platform to generate 150-bp paired-end reads at a target depth of 100 million reads per sample. The same workflow was used for both cohorts.

### Read processing and differential expression

Adapters and low-quality bases were trimmed with fastp v0.23.2^38^. Reads were aligned to GRCh38 using HISAT2 v2.2.1^39^ with default settings. Gene-level read pairs were counted using featureCounts v2.0.6^40^ and Ensembl release 112 annotations. Sequencing quality metrics were summarized with MultiQC v1.15.dev0^41^. Genes with a mean raw count >2 in the discovery cohort were retained for transcriptome-wide characterization.

Gene-level differential expression was performed using with DESeq2 v1.42.0. Primary discovery models included diagnostic group, age, sex, body mass index (BMI), and recruitment center. Unlike the other subgroup analyses, the LTS sensitivity analysis additionally adjusted for chlorpromazine-equivalent dose at the time of blood collection, alongside age, sex, and BMI, with group retained as the main explanatory variable. Differentially expressed genes (DEGs) were defined by a Benjamini-Hochberg (BH) false discovery rate (FDR) <0.05 and an absolute log□fold change (log_2_FC) >1. Tianjin data were analyzed separately using the same differential expression thresholds. Cross-cohort concordance was assessed by comparing the directions of effects for genes and Gene Ontology (GO) terms meeting the respective significance criteria in both cohorts.

### Coexpression and functional analyses

Weighted gene coexpression network analysis (WGCNA) was performed using WGCNA v1.74 in the 467 discovery participants. Genes were filtered with edgeR “filterByExpr”, normalized using the trimmed mean of M values (TMM), and transformed to log_2_ counts per million (CPM) with a prior count of 2. The 50% of genes with the highest median absolute deviation were retained for network construction. A signed network was constructed with a soft-thresholding power of 10. Modules were identified by average-linkage clustering of topological overlap followed by dynamic tree cutting, with a minimum module size of 50. Modules with eigengene dissimilarity <0.15 were merged. Group differences in module eigengenes were assessed using covariate-adjusted linear models in limma, with FDR correction across modules.

GO over-representation analysis of differentially expressed genes used the hypergeometric test in clusterProfiler v4.10.0 with human gene annotations from “org.Hs.eg.db” v3.18.0. Gene set enrichment analysis (GSEA) used the full list of tested genes ranked by log_2_FC. Gene sets containing up to 500 genes were evaluated, and significance was defined at FDR <0.05 within each analysis.

For the pathway network, enriched terms with identical leading-edge gene sets were merged. Pairwise Jaccard similarities between the remaining leading-edge sets were used to construct a graph, with connected components defined at a similarity threshold of 0.15. Four candidate programs involving RNA splicing, translation initiation, endosomal sorting, and bioenergetics were used to annotate the components. STRING protein associations with a combined score ≥0.70 were used to visualize relationships among protein-coding leading-edge genes. Sample-level program scores were calculated using single-sample GSEA on filtered, TMM-normalized log_2_CPM. Covariation among scores was assessed using partial Spearman correlations adjusted for diagnosis, age, sex, BMI, and recruitment center, with FDR correction across the six program pairs.

### Tissue-source inference and clinical associations

BayesPrism^26^ was applied to discovery-cohort plasma cfRNA profiles using GTEx v8 tissue expression references^12^. The primary reference distinguished cortical, subcortical, and cerebellar/spinal regions alongside 25 non-CNS categories. A second reference combined the non-cortical CNS categories and retained the same non-CNS categories. The two references were fitted separately. The outputs were interpreted as relative tissue-associated contributions to the plasma cfRNA profile.

Group differences were tested using the propeller t-test on logit-transformed contributions, with Benjamini-Hochberg correction across tissue categories within each comparison. Sensitivity analyses used the arcsine square-root transformation, Mann-Whitney tests on the original proportions, and linear models of logit-transformed contributions adjusted for age, sex, BMI, and recruitment center^42^. Clinical associations were assessed using Spearman correlations between untransformed CNS source estimates and available clinical scores. FDR correction was applied across the full set of source-score comparisons^14,15,26^.

Pearson correlations of centered log-ratio (CLR)-transformed tissue contribution estimates were used to characterize covariation between inferred CNS and peripheral sources^43,44^. Pairwise log ratios were screened for associations with schizophrenia, and selected ratios were evaluated in overall and illness-stage comparisons with healthy controls. Covariate-adjusted models were fitted as sensitivity analyses. Group differences were summarized using Cohen’s d and bootstrap 95% confidence intervals. Permutation tests accounted for screening multiple candidate ratios.

### Classifier development and clinical associations

An elastic-net logistic regression classifier was trained to distinguish schizophrenia from healthy controls using cfRNA expression alone^45^. Discovery performance was assessed by 10 repeats of fivefold nested cross-validation stratified by diagnosis and center, with out-of-fold areas under the receiver operating characteristic curve (AUCs) summarized as mean ± standard deviation (SD) across repeats. Genes detected in fewer than 50% of training samples were excluded within each model fit. The model was refitted on the complete Discovery cohort to obtain the full model, and applied without further fitting to the independent validation cohort.

Illness-course discrimination was assessed from the nested out-of-fold predictions for FES, MCS, and LTS, each compared with the shared HC group. Genes with nonzero coefficients in at least 80% of the 50 outer-fold fits defined the 47-gene panel. The classifier was then refitted on the complete Discovery cohort using these genes and evaluated in the Tianjin cohort.

Among Discovery participants with schizophrenia, Spearman correlations were calculated between log (CPM + 1) expression of each panel gene and PANSS positive and negative scores, SANS-S, and PSP. P values were adjusted across the 47 genes within each scale using the Benjamini-Hochberg procedure. Genes with |ρ| > 0.30 for PANSS positive scores were displayed in the correlation plots. Analyses were performed in R (glmnet, pROC and caret).

### Statistical analysis

Analyses were conducted in R v4.3.3. Continuous variables were summarized as means with standard deviations or medians with interquartile ranges, and categorical variables as counts and percentages. Demographic comparisons used Welch’s t-test, Pearson’s χ² test, or Fisher’s exact test as appropriate. Principal component analysis (PCA) and permutational multivariate analysis of variance (PERMANOVA) were applied to variance-stabilized expression profiles. The latter used Euclidean distances and 999 permutations, with diagnosis as the grouping variable in the unadjusted global PERMANOVA analysis.

### Previous presentation

Preliminary results of this study were presented orally by the corresponding author, Feng Zhu, Ph.D., at the 24th Academic Conference of the Chinese Society of Psychiatry (Chinese Medical Association), Changsha, China, September 12, 2026.

## Author contributions

Yiyang Wang, Chune Li, Wen Lu, Xue Li, Xiancang Ma, Ruijin Guo and Feng Zhu conceived and designed the study. Wen Lu and Xue Li led sample collection for the cohorts, with contributions from Cailing Wei, Yijun Li and Xueqin Song. Yiyang Wang led the interpretation of the results, with contributions from Chune Li, Wen Lu, Xue Li and Bao Zhang. Shutian Lin led the data analysis, with contributions from Xue Li, Yanmei Ju, Shen Li and Huiyao Zhao. Yiyang Wang, Chune Li and Wen Lu drafted the manuscript. Feng Zhu, Ruijin Guo, Bao Zhang and Wei Wang critically revised the manuscript for important intellectual content. Wei Wang, Yudan Zhang and Zhao Yang provided administrative, technical or material support. Xiancang Ma, Ruijin Guo and Feng Zhu obtained funding and supervised the study. Yiyang Wang, Chune Li, Xiancang Ma, Ruijin Guo and Feng Zhu had full access to the study data and take responsibility for the integrity of the data and the accuracy of the analyses.

## Data availability

Deidentified individual participant data that support the results reported in this article, along with the study protocol and statistical analysis plan, will be made available to researchers who provide a methodologically sound proposal. Proposals should be directed to; to gain access, data requestors will need to sign a data access agreement.

## Acknowledgments

We thank the BioBank at the First Affiliated Hospital of Xi’an Jiaotong University for sample storage, and Shaan Probiomicros Co., Ltd. (Taizhou, China) and mBioU Biopharma Co., Ltd. (Ningbo, China) for their professional sequencing and bioinformatics services.

---

**Fig. S1.**
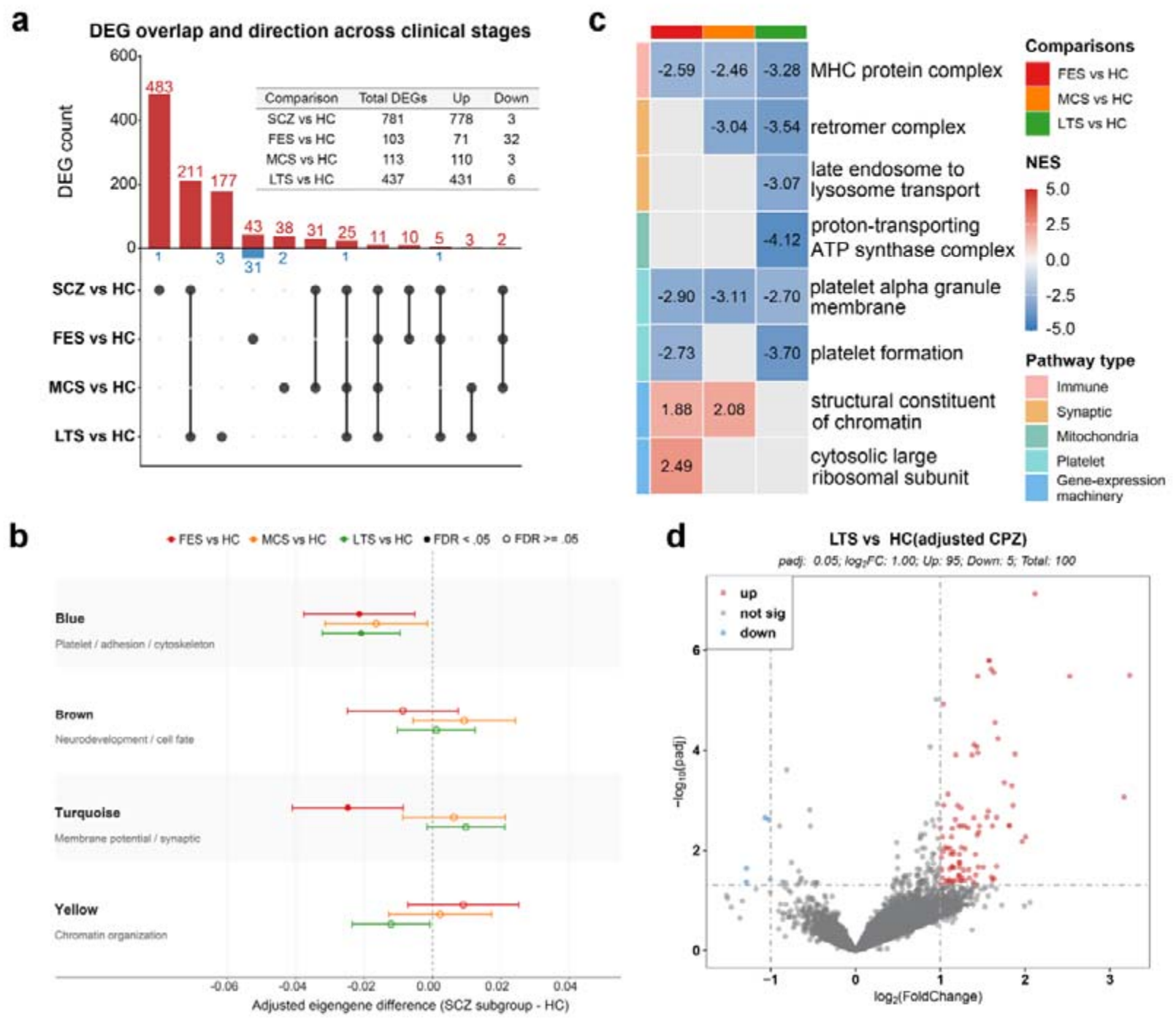
Illness-stage plasma cfRNA profiles and antipsychotic-dose sensitivity analysis. **a** DEGs across the four contrasts. Bars above zero, upregulated (red); below zero, downregulated (blue); filled dots, the contrasts contributing to that pattern; the adjacent table gives totals. **b** Module eigengene difference for each stage group against the same 187 healthy controls. Dot, mean adjusted difference; bar, 95% CI; filled, FDR < 0.05; open, not significant. **c** GSEA NES for the three stage comparisons. Only terms meeting the significance threshold are annotated with NES values. **d** LTS vs. HC in a sensitivity model including chlorpromazine-equivalent dose (100 DEGs). cfRNA, cell-free RNA. CI, confidence interval. DEGs, differentially expressed genes. FDR, false discovery rate. FES, first-episode schizophrenia. GSEA, gene set enrichment analysis. HC, healthy control. LTS, long-term schizophrenia. MCS, mid-course schizophrenia. MHC, major histocompatibility complex. NES, normalized enrichment score. SCZ, schizophrenia. Adjusted P values are denoted by padj.

**Fig. S2.**
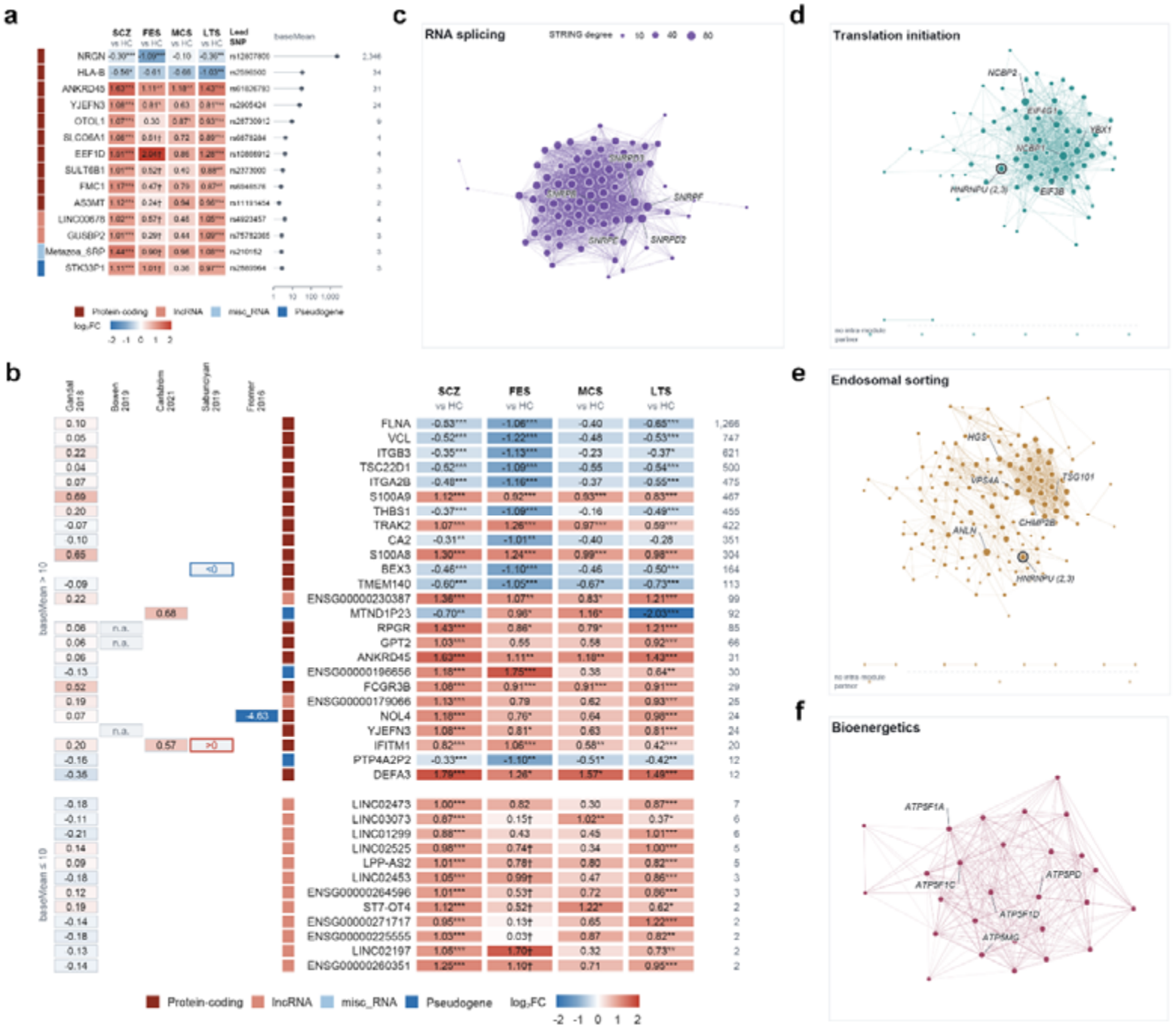
Schizophrenia risk genes and comparison of plasma cfRNA with published brain and blood expression findings. **a** The 14 genome-wide significant schizophrenia risk genes recovered in plasma cfRNA, grouped by gene biotype. Fill and the printed number give the log_2_FC on a symmetric -2.1 to +2.1 scale; asterisks indicate FDR thresholds (* < 0.05, ** < 0.01, *** < 0.001). The dagger (†) indicates that the adjusted P value was unavailable after DESeq2 independent filtering; † marks genes whose padj is unavailable because DESeq2 independent filtering removed them from that comparison. Right, baseMean on a log_10_ scale. **b** Comparison of plasma cfRNA expression changes with previously reported changes in postmortem brain tissue and peripheral blood for selected genes, with the same conventions as **a**. Left block, the value reported by each study, one column per study: a number is that study’s log_2_FC, “<0” or “>0” means that only a direction was reported, and “n.a.” means the gene was not reported. **c-f** Protein-protein association networks of the splicing, translation-initiation, endosomal-sorting and bioenergetics modules. Nodes, leading-edge genes with at least one partner inside the same module; edges, STRING v12.5; node size, node degree in the full network; italic labels, the highest-degree genes. BH, Benjamini-Hochberg. cfRNA, cell-free RNA.

**Fig. S3.**
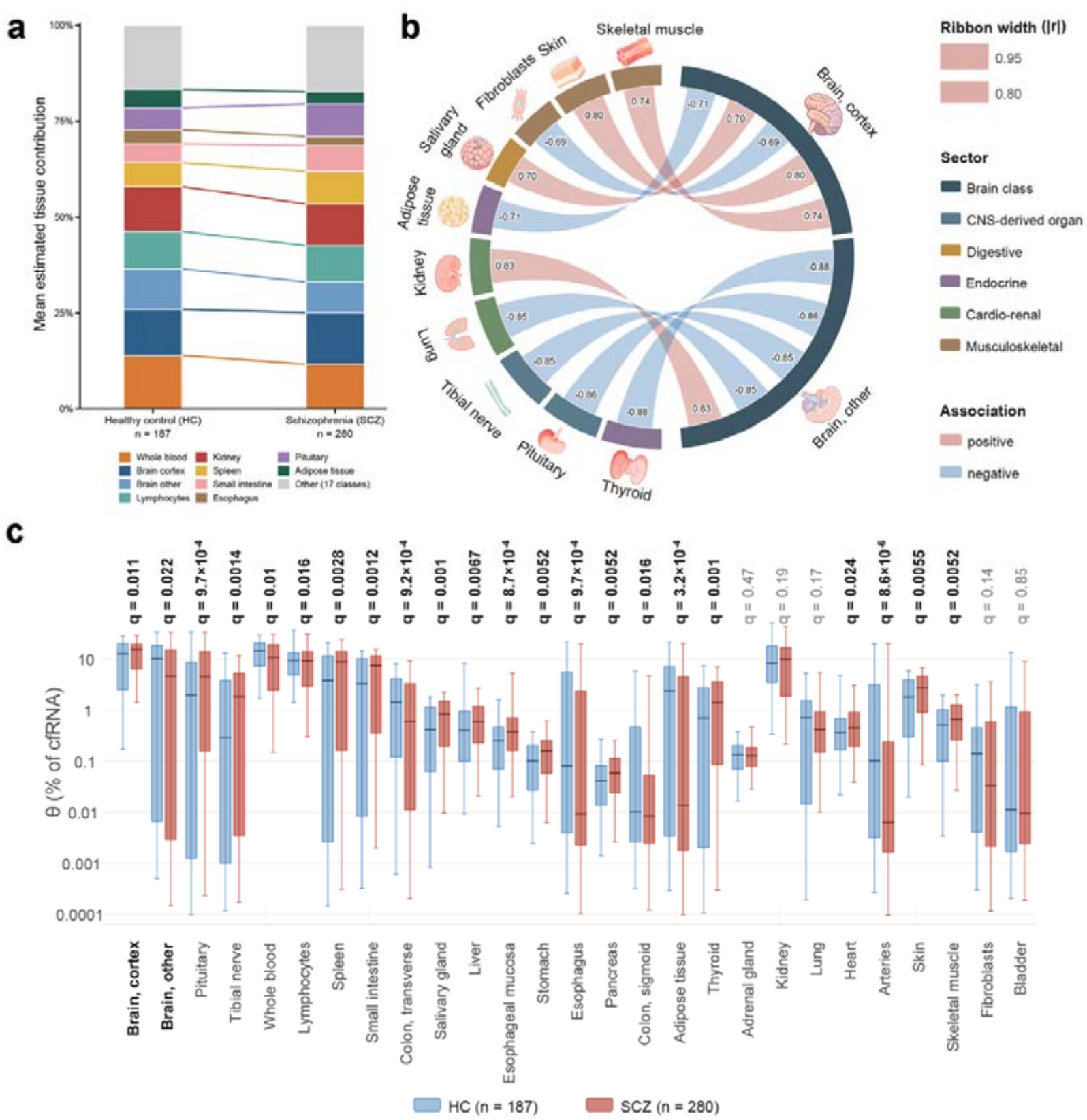
Sensitivity analysis using a two-category CNS reference. **a** Mean estimated tissue contributions in schizophrenia and healthy controls. The reference distinguishes the cortex from pooled non-cortical CNS regions. Ten categories are labeled, and the remaining 17 are pooled for display. **b** Pearson correlations between centered log-ratio-transformed source estimates for each CNS category and its five most strongly correlated peripheral categories. Ribbon width indicates the absolute correlation coefficient. c Group comparisons of the 27 inferred source contributions using the logit-transformed propeller test, with Benjamini-Hochberg correction across categories. CNS, central nervous system. The figure labels the resulting FDR values as q.

**Fig. S4.**
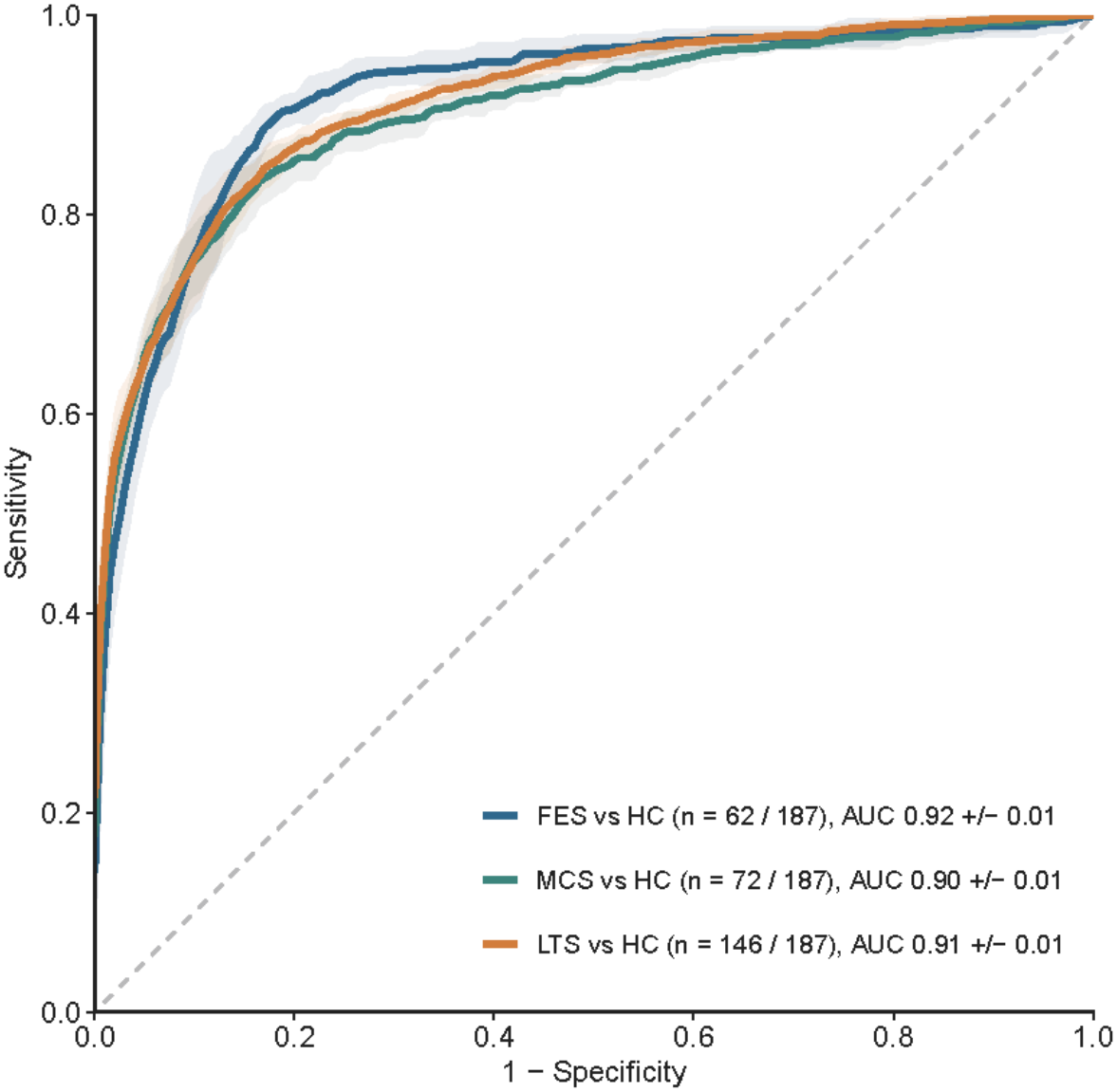
Receiver operating characteristic (ROC) curves for first-episode schizophrenia (FES), mid-course schizophrenia (MCS), and long-term schizophrenia (LTS), each compared with the same 187 discovery healthy controls using nested out-of-fold predictions from the full model. Lines show the mean curves across 10 repeats, and shading denotes ±1 standard deviation.

